# Novel F-type tailocin in pediatric bloodstream isolates of *Pseudomonas aeruginosa* selectively kills a globally disseminated high-risk clone

**DOI:** 10.64898/2026.12.23.26371033

**Authors:** Himadree Sarkar, Nazifa Tabassum, Dipu Chandra Das, Mohammad Daniyal Karim, Arif Mohammad Tanmoy, Rajan Saha Raju, Hafizur Rahman, Shamsun Nahar, Md Hasanuzzaman, Mohammad Shahidul Islam, Mahfuza Shirin, Reaz Mobarak, Mirza Md. Ziaul Islam, Md Mahbubul Hoque, Md Monir Hossain, ASM Nawshad Uddin Ahmed, Samir Kumar Saha, Yogesh Hooda, Senjuti Saha

**Affiliations:** Child Health Research Foundation, Dhaka, Bangladesh; Department of Neonatal Medicine and NICU, Bangladesh Shishu Hospital and Institute, Dhaka, Bangladesh; Department of Epidemiology and Research, Bangladesh Shishu Hospital and Institute, Dhaka, Bangladesh; Department of Pediatric Infectious Diseases and Community Pediatrics, Bangladesh Shishu Hospital and Institute, Dhaka, Bangladesh; Department of Neonatology, Bangladesh Institute of Child Health, Dhaka, Bangladesh; Department of Microbiology, Bangladesh Shishu Hospital and Institute, Dhaka, Bangladesh

**Author notes:** Co-correspondence to Yogesh Hooda, PhD, Child Health Research Foundation, Dhaka 1207, Bangladesh, AND Senjuti Saha, PhD, MPH, Child Health Research Foundation, Dhaka 1207, Bangladesh. Himadree Sarkar and Nazifa Tabassum contributed equally to this work.

## Abstract

*Pseudomonas aeruginosa* is a major cause of difficult-to-treat infection because of intrinsic and acquired antimicrobial resistance and the global spread of high-risk clones, such as ST235. As treatment options narrow, alternative strategies such as phages and phage-tail-like bacteriocins, also known as tailocins, are being explored. Tailocins are phage-derived protein complexes that kill bacteria with high specificity but, unlike phages, do not replicate in the target cell. In *P. aeruginosa*, tailocins occur as contractile R-types and noncontractile F-types and are encoded in almost every genome sequenced to date. However, their diversity and activity against invasive clinical isolates remain poorly understood, particularly in low- and middle-income settings. Here, we analyzed 48 bloodstream isolates of *P. aeruginosa* collected from children treated at four hospitals in Bangladesh between 2010 and 2021. Whole-genome sequencing revealed a diverse population structure with 35 sequence types, including six high-risk clones and nine multidrug-resistant isolates, and showed that all isolates encoded at least one tailocin, including three previously undescribed F-type tailocins designated F13, F14, and F15 here. These were mosaic variants, with divergence concentrated in predicted specificity regions. Functional testing of induced lysates against all 35 circulating sequence types revealed distinct killing spectra, and a cocktail of three tailocins (R1, F2, and F10) was predicted to kill 31 of the 35 STs. Notably, F2 and F13 killed all six ST235 isolates, the predominant multidrug-resistant clone in this collection. These findings expand current understanding of tailocin diversity in clinical *P. aeruginosa* and identify a novel F-type tailocin with strong activity against ST235.

## INTRODUCTION

*Pseudomonas aeruginosa* is an opportunistic Gram-negative pathogen and a major cause of healthcare associated infections, particularly in immunocompromised patients, individuals with chronic lung disease, burn wound patients, and neonates (1, 2). Its clinical importance is amplified by its ability to survive in hospital environments, form biofilms, acquire and maintain resistance determinants, and disseminate globally (1, 3). As a result, *P. aeruginosa* is recognized as one of the ESKAPE pathogens (*Enterococcus faecium*, *Staphylococcus aureus*, *Klebsiella pneumoniae*, *Acinetobacter baumannii*, *Pseudomonas aeruginosa*, and *Enterobacter* spp., named for their ability to evade clinical treatment) and remains on the World Health Organization (WHO) bacterial priority pathogens list, underscoring the urgent need for new approaches to control infection beyond conventional antibiotics (4–6).

As treatment options narrow, alternative antibacterial strategies such as phage therapy are gaining increasing traction (7–9). One related but distinct class of antibacterial agents is phage-tail-like bacteriocins, also known as tailocins, which are high-molecular-weight protein complexes that resemble bacteriophage tail structure and are naturally produced by bacteria. Tailocins retain the potent and highly specific killing activity of phage tails but, unlike phages, do not carry genetic material that can replicate in the target cell (10)*. P. aeruginosa*, tailocins occur as R-type (rigid) and F-type (flexible) particles, which differ in structure, mechanism of action, and target specificity, and are released upon lysis of the producing cell (10–12). Their specificity, non-replicative nature, and potential for engineering have made tailocins attractive candidates for precision antimicrobials (13, 14). Subsequent preclinical optimization studies further renewed interest in tailocins as platforms for developing targeted antibacterial agents (14).

This gap is especially marked in low- and middle-income countries (LMICs), where the burden of *P. aeruginosa* infections is high but the genomic data and investigation of alternative antimicrobials remain limited. Resistance to multiple antibiotic classes is more frequent in LMICs than in high-resource settings, with multidrug-resistance rates exceeding 50% in countries including India, Pakistan, and Vietnam (15, 16). Mortality rates are estimated to be higher for invasive infections, ranging between 43.2% and 58.8% (17). In Bangladesh, only a handful of *P. aeruginosa* genomes have been reported to date, including isolates from burn wounds and hospital wastewater, providing little insight into the diversity of invasive strains circulating in children or the distribution of clinically important high-risk clones (18–20). Several globally disseminated high-risk clones, including ST235, ST357, and ST654, are strongly associated with multidrug-resistance and some have been linked to poor clinical outcomes (3, 21–25). Whether clinical isolates from Bangladesh belong to high-risk clones, and harbor distinct tailocin repertoires, including tailocins active against such clones, is unknown.

Here, we analyzed 48 invasive *P. aeruginosa* isolates collected from children treated at four hospitals in Bangladesh between 2010 and 2021. We used whole genome sequencing to define *P. aeruginosa* population structure, antimicrobial resistance profiles, and tailocin gene content, and we functionally assessed induced tailocins against the sequence types (ST) present in the collection. This study provides one of the first integrated genomic and functional analyses of tailocins in invasive pediatric *P. aeruginosa* isolates from Bangladesh, helping bridge local surveillance gaps and inform therapeutic discovery. We show that these isolates encode diverse R- and F-type tailocins, including three previously undescribed F-type tailocins. We further identify one of these novel tailocins as having strong killing activity against ST235, the most common high-risk clone of *P. aeruginosa* identified in this study. These findings expand current understanding of tailocin diversity in *P. aeruginosa* and identify a novel F-type tailocin with clinically relevant clone-specific activity.

## MATERIALS AND METHODS

### Ethical considerations

The surveillance protocol was approved by the Institutional Review Board of Bangladesh Institute of Child Health, Bangladesh Shishu Hospital and Institute (BSHI). Specimens were collected as part of routine patient care.

### Collection and identification of *Pseudomonas aeruginosa* isolates

The 48 *P. aeruginosa* isolates were obtained from the biobank of the Child Health Research Foundation (CHRF), Bangladesh. The isolates were selected from blood samples collected between 2010 and 2021 from children younger than 10 years of age and had associated metadata. These isolates were originally collected through the routine clinical microbiology surveillance conducted by CHRF at four hospitals in Bangladesh: Bangladesh Shishu Hospital and Institute, Dr. M R Khan Shishu Hospital and Institute of Child Health, Chattogram Maa-O Shishu Hospital, and Kumudini Women’s Medical College and Hospital. As part of the surveillance, *P. aeruginosa* was isolated from the blood specimens of the pediatric patients following standard laboratory identification methods. Briefly, blood specimens were inoculated in Tryptic Soy Broth (TSB) media or Bactec media followed by subculture onto blood agar, chocolate agar, and MacConkey agar media and identified based on gram staining (gram negative bacilli), colony morphology (colorless or brownish greenish color) and biochemical tests, including Triple Sugar Iron (TSI), Motility Indole Urease (MIU), and Simmons citrate tests. On biochemical testing, isolates showing citrate positivity and motility, together with a red slant, unchanged butt, and no gas production in TSI medium, were classified as non-Enterobacteriaceae. Oxidase positive isolates were provisionally identified as *Pseudomonas* spp. Species confirmation was performed by conventional PCR targeting the *P. aeruginosa* O-antigen acetylase gene, using primers and reaction conditions described previously (26). For PCR template preparation, a single colony was suspended in a 50 μL sterile Tris EDTA buffer, heated at 95°C for 15 min, and the lysate was used directly in the amplification reaction. Confirmed *P. aeruginosa* isolates were preserved in skim milk tryptone glucose glycerol (STGG) at −80°C for long-term storage and were revived for this study.

### Antibiotic susceptibility testing

Antibiotic susceptibility testing was performed for all 48 isolates using the Kirby-Bauer disc diffusion method, and the results were interpreted according to Clinical and Laboratory Standards Institute (CLSI) 2026 guidelines (CLSI M100, 2026) (27). The isolates were tested against nine antibiotics including a combination antibiotic as recommended for *P. aeruginosa* by CLSI 2026 guideline: amikacin, cefepime, ceftazidime, ciprofloxacin, imipenem, levofloxacin, meropenem, netilmicin and piperacillin-tazobactam. Isolates categorized as intermediate or resistant were considered non-susceptible for the purposes of this study.

### Whole genome sequencing

Whole genome sequencing was performed for all 48 isolates using Illumina paired-end sequencing with 150 bp reads. Sixteen isolates were sequenced at CHRF, Bangladesh, on an Illumina NextSeq 2000 platform, 27 isolates were sequenced at the Wellcome Sanger Institute, United Kingdom, on an Illumina HiSeq 4000 platform, and 5 isolates were sequenced at the Oxford University Clinical Research Unit, Vietnam on an Illumina MiSeq platform. Raw Illumina sequencing reads were assessed for quality using FastQC v0.11.5, adapter trimming and quality filtering were performed using fastp (28), followed by de novo assembly using Unicycler (29). Across all isolates, the mean genome coverage was 96.25% and the mean sequencing depth was 78.23×. Raw sequence reads are available under ENA study accession PRJEB88939. Isolate level sequencing depth, coverage, and sequencing sites are provided in Table S1.

### SNP based phylogenetic analysis, multilocus sequence typing, detection of antimicrobial resistance genes, and O-serotyping

Raw FASTQ reads were aligned to the *P. aeruginosa* PAO1 reference genome (NC_002516.2) using BWA (30). Candidate single nucleotide polymorphisms were identified using SAMtools v1.17 (31) and BCFtools v1.18 (32), where SNPs with a Phred-quality score of >20 were retained. SNPs located in phage associated regions were identified using PHASTER (33), and recombinant regions were identified using Gubbins v3.3.0 (34). These regions were excluded prior to phylogenetic reconstruction. A maximum likelihood phylogeny was inferred from the filtered SNP alignment using RAxML-NG v1.0.1 (35), using the GTR+GAMMA substitution model with 100 bootstrap replicates. The tree was rooted by including *Pseudomonas putida* (ERR2728562) as an outgroup.

Multilocus sequence typing (MLST) was performed by comparing assembled contigs against the PubMLST database (36). Antimicrobial resistance genes were identified using ResFinder v4.7.2 (37) with default identity and coverage thresholds. In silico O-antigen serotyping was performed for all isolates using pasty with camlhmp v1.1.3 and pasty schema v2.2.1 (38–41).

### Identification, subtyping, and comparative analysis of tailocin clusters

Tailocin gene clusters were identified in all 48 genome sequences by extracting the genomic region between the anthranilate synthase component I gene (*trpE*) and anthranilate synthase component II gene (*trpG*), which contains both R-type and F-type tailocin loci in *P. aeruginosa* (42). *P. aeruginosa* whole genomes were initially annotated using Prokka v1.14.6 (43), and the extracted regions were subsequently re-annotated using Pharokka v1.7.1 (44), and were compared with the reference strain PAO1, which encodes an R2 F2 tailocin cluster. This comparison was used to determine whether each isolate carried R-type tailocins, F-type tailocins, or both.

For R-type tailocin subtyping, previously characterized reference strains were used as representatives of each subtype: PAK (NZ_LR657304.1) for R1, PAO1 (NC_002516.2) for R2, and NCGM2.S1 (NC_017549.1) for R5. Because the tail fiber sequences of R2, R3, and R4 are highly similar, with greater than 98% identity, these were grouped together as R2, following previous work (45). Protein sequences of pyoR6 and pyoR7 corresponding to tail fiber and tail fiber chaperone, were concatenated per isolate and aligned with the reference sequences using MAFFT v7.520 with the auto option which selected the L-INS-i algorithm (BLOSUM62 scoring matrix) , and a maximum likelihood phylogeny was generated using IQ-TREE 2 v2.2.6 (46). The best-fit amino acid substitution model was WAG+I selected by ModelFinder. Branch support was assessed using ultrafast bootstrap approximation with 10,000 replicates.

For F-type tailocin subtyping, protein sequences from pyoF10 to genes upstream of trpG were taken, encompassing tail tip proteins, central fibers, and specificity determinant genes, and compared with previously defined F-type reference clusters (12). The following references were used: PAK (NZ_LR657304.1) for F1, PAO1 (NC_002516.2) for F2, NCTC10299 (NZ_CABEES010000001.1) for F4, PA14 (NZ_KE136335.1) for F5, PA12 (NZ_AP024513.1) for F6, RWTC01000006.1 for F7, NZ_AJXX01000175.1 for F8, PA7 (NC_009656.1) for F9, NZ_LLTW01000001.1 for F10, JNQH-PA027 (NZ_CP089236.1) for F11, and M18 (NC_017548.1) for F12. No sequenced representative is currently available for F3 (12). The regions were concatenated for each isolate using MAFFT v7.520 with the option which selected the L-INS-i algoritm (BLOSUM62 scoring matrix). Maximum likelihood phylogeny was constructed using IQ-TREE2 v2.2.6 using model finder option with 10,000 ultrafast bootstrap replicates to assign F-type tailocin subtypes based on the extracted protein sequences. PMB+F+I+R3 was selected as the best-fit amino acid model for this dataset.

For isolates carrying F-type tailocins that were previously undescribed, BLASTp web version with default parameters was used to compare predicted protein sequences of *pyoF10* to *pyoF15* with the corresponding proteins of reference strains. Gene maps were generated in R using the packages: gggenomes and gggenes (47, 48).

### Nomenclature of tailocin subtypes

Tailocin subtypes were named following the convention established previously (12), in which R-type subtypes are designated R1–R5 and F-type subtypes F1–F12 on the basis of the specificity-determining region. Clusters in this collection that grouped with a reference cluster in the maximum likelihood phylogeny were assigned the corresponding existing subtype label. Clusters that did not group with any previously defined subtype, and that were distinguishable from all reference clusters by BLASTp comparison across pyoF10 to pyoF15, were treated as previously undescribed subtypes and numbered sequentially from the highest designation previously described (12). The three novel clusters reported here were therefore designated F13, F14, and F15. Additional description of the proposed nomenclature are provided in Supplementary text S1.

### Induction and partial purification of tailocins

Eleven isolates were selected for tailocin induction and activity testing, one representative per unique tailocin subtype or subtype combination identified in the collection (chosen at random when multiple isolates shared the same subtype or combination): R1, R2, R5, F10, F13, F15, R1 F2, R1 F11, R2 F2, R2 F11, and R5 F14. Initial screening and replicate confirmation were performed using both induced lysates and partially purified preparations, and tailocin activity was confirmed by spot dilution assays.

Tailocins from these 11 isolates (CHRF_PA_001, CHRF_PA_005, CHRF_PA_006, CHRF_PA_009, CHRF_PA_012, CHRF_PA_014, CHRF_PA_017, CHRF_PA_041, CHRF_PA_042, CHRF_PA_045, and CHRF_PA_051) were induced as follows. Each strain was grown overnight in 2 mL tryptic soy broth (TSB) at 37°C. Overnight cultures were diluted 1:50 into fresh TSB and incubated at 37°C with shaking at 180 rpm until the optical density at 600 nm reached approximately 0.4. Mitomycin C was then added to a final concentration of 2 μg/mL, and cultures were incubated at 30°C with shaking at 180 rpm for ∼3 h or until visible lysis was observed. Chloroform was then added to maximize lysis, followed by incubation for 10 min at 37°C. Lysates were clarified by centrifugation at 10,000 × g for 10 min, and the supernatants were collected and stored at 4°C for downstream killing assays. Tailocins were induced in three independent biological replicates.

For partial purification, strains were grown overnight in 2 mL TSB at 37°C, and 10 mL cultures were prepared by inoculating 200 μL of overnight culture into fresh medium. After growth to an OD_600_ of approximately 0.4, cultures were induced with mitomycin C at a final concentration of 2 μg/mL and incubated at 30°C until visible lysis was observed. 2 - 3 drops of chloroform were added, cultures were incubated for 10 min, and supernatants were clarified by centrifugation at 10,000 x g for 10 min. Clarified supernatants were filtered through a 0.22 μm filter and subjected to ammonium sulfate precipitation following a previously described protocol (49). Briefly, ammonium sulfate was added to 30% saturation (16.4 g per 100 mL) and dissolved on ice for 30 min. The precipitate was pelleted by centrifugation at 16,000 × g for 37.5 min at 4°C and resuspended in 1 mL TSB for subsequent use.

### Spot assays and determination of killing spectra

Tailocin activity was assessed by spot assay against target *P. aeruginosa* isolates. Target strains were grown overnight in 2 mL TSB. Double layer agar plates were prepared by mixing 100 μL of overnight culture with 4 mL of 0.7% tryptic soy agar containing 20 μL proteinase K (100 μg/mL) to suppress S-type bacteriocin activity and overlaying this mixture onto tryptic soy agar plates. Three microliters of induced lysate or partially purified tailocin preparation were spotted onto the bacterial lawn. Samples producing zones of inhibition were serially diluted up to 10^7^ fold and the dilutions were spotted to distinguish tailocin-mediated killing from bacteriophage-induced plaque formation. Clear zones that progressively faded with serial dilution were interpreted as consistent with tailocin activity. The induced tailocins were unable to kill the producer strains which acted as a negative control. Lysates were tested once in each of two independent biological replicates, while partially purified preparations were assessed once in a single replicate. A heatmap summarizing tailocin killing spectra was generated in R using the package tidyheatmaps, based on normalized values from three replicates.

## RESULTS

### Population structure of invasive pediatric *P. aeruginosa* isolates from Bangladesh

We sequenced and analyzed 48 invasive *P. aeruginosa* isolates collected from children younger than 10 years of age, treated at four hospitals in Bangladesh between 2010 and 2021 (Figure 1). Among these 48 isolates, 22 (45.8%) were from neonates, underscoring the importance of this pathogen in early childhood invasive infection in our setting. To our knowledge, this represents the largest sequenced collection of invasive pediatric *P. aeruginosa* isolates reported from Bangladesh to date. Details of the cases and sequences are provided in Table S1.

**Figure 1.**
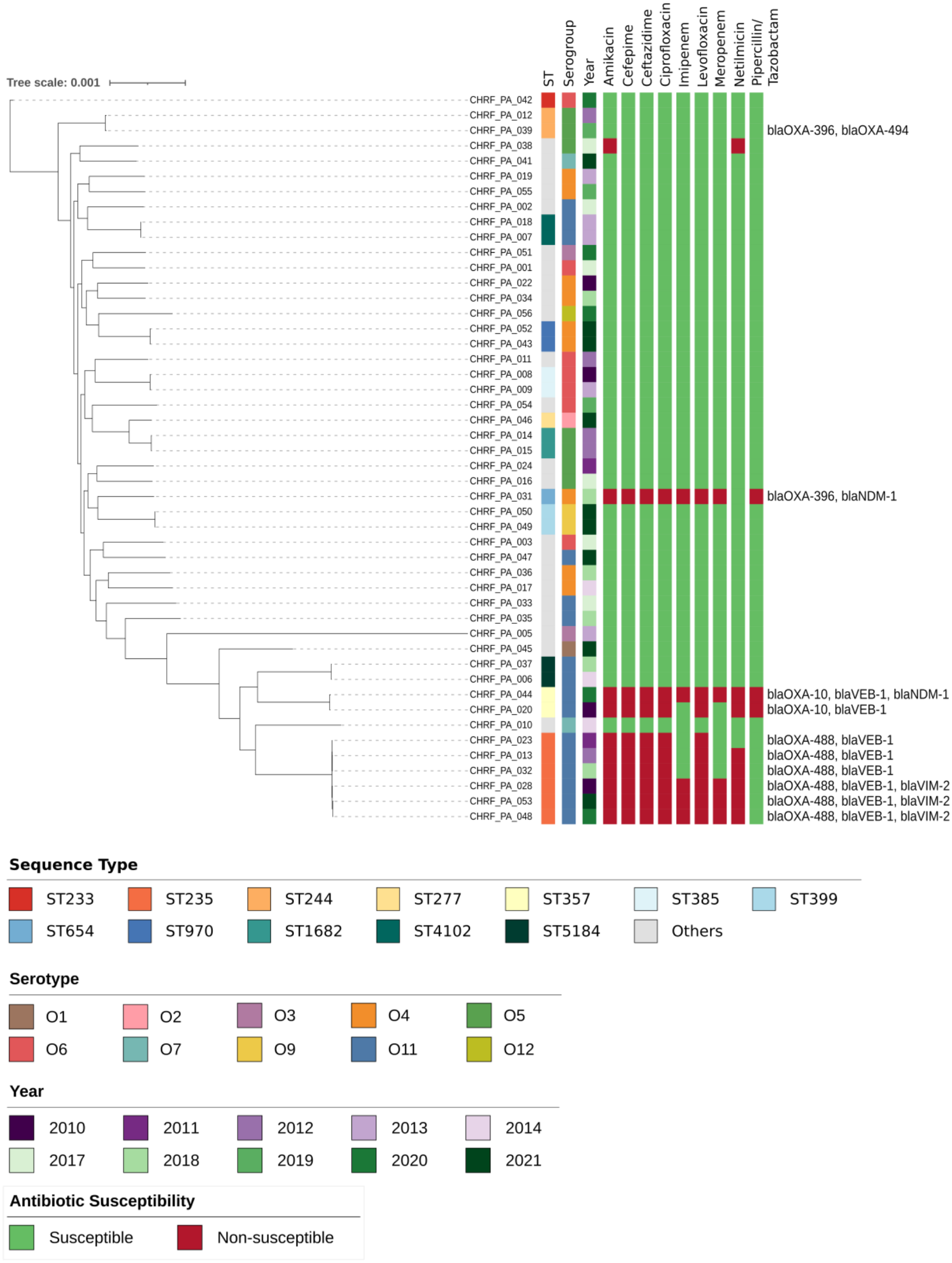
Maximum likelihood phylogeny of 48 invasive *Pseudomonas aeruginosa* isolates from Bangladeshi children, inferred from whole genome single nucleotide polymorphisms after filtering phage associated and recombinant regions. Tree is annotated by sequence type, with colored labels indicating sequence types represented by two or more isolates and high-risk clones. The remaining STs, each represented by a single isolate, are listed in Table S1. Additional annotations include serogroup, year of isolation, phenotypic susceptibility to amikacin, cefepime, ceftazidime, ciprofloxacin, imipenem, levofloxacin, meropenem, netilmicin and piperacillin-tazobactam according to the CLSI 2026 guidelines, and β-lactamase genes detected by ResFinder.

Whole genome sequencing followed by phylogenetic analysis and multilocus sequence typing revealed substantial population diversity across the collection (Figure 1). Among the 48 isolates, we identified 35 sequence types (STs), indicating that invasive pediatric *P. aeruginosa* infections in Bangladesh are not dominated by a single lineage. ST235 was the most frequent sequence type, represented by six isolates (CHRF_PA_013, CHRF_PA_023, CHRF_PA_028, CHRF_PA_032, CHRF_PA_048, CHRF_PA_053), encompassing 12.5% of the total isolates. Eight additional sequence types were each represented by two isolates, and the remaining sequence types were singletons. 30 sequence types were previously defined, and 5 unique STs were newly assigned at the time of analysis, revealing extensive genomic diversity within this invasive pediatric *P. aeruginosa* collection. All 35 sequence types are shown in Figure 1 and listed in Table S1.

Serogroup distribution also revealed that a total of 10 serogroups were circulating between 2010 and 2021, implying heterogeneity of the circulating serogroups. Among these, O11 was found to be the most abundant in our dataset, present in 16 isolates, representing 8 different STs, including ST235. These were present across all the years. O4 was the second most prevalent serogroup, present in 9 isolates across 8 unique STs. O1, O2, and O12 antigens were present in one isolate each. The remaining 20 isolates carried O3, O5, O6, O7, and O9 serogroups which encompasses 16 unique sequence types, two of them are high-risk clones, ST233 and ST244.

### High-risk multidrug-resistant clones define the clinical context of the isolate collection

To define the clinical relevance of this isolate collection, all 48 *P. aeruginosa* isolates were subjected to antibiotic susceptibility testing by Kirby-Bauer disc diffusion against nine antibiotics and antibiotic combinations recommended by the CLSI 2026 guidelines for treatment of *P. aeruginosa* infections, amikacin, cefepime, ceftazidime, ciprofloxacin, imipenem, levofloxacin, meropenem, netilmicin and piperacillin-tazobactam (27).

Susceptibility was interpreted according to CLSI 2026 guidelines, and isolates categorized as intermediate or resistant were considered non-susceptible (Figure 1). Overall, 38/48 isolates were susceptible to all antibiotics tested, whereas 10/48 were non-susceptible to at least one antibiotic. Nine isolates met the definition of multidrug resistance (∼19%), defined as non-susceptibility to at least one agent in three or more antibiotic classes (50).

Although antibiotic susceptible isolates were distributed across a wide range of sequence types, all nine multidrug-resistant isolates belonged to globally recognized high-risk clones. Specifically, six belonged to ST235, two to ST357, and one to ST654. In total, six high-risk clones were identified in the collection: ST233, ST235, ST244, ST277, ST357, and ST654 (21). Of these, ST235 was both the most frequent high-risk clone and the dominant multidrug-resistant lineage. By contrast, ST233, ST244, and ST277 were susceptible to the antibiotics tested.

Screening of genome sequences for antimicrobial resistance determinants showed that the multidrug-resistant high-risk clones carried clinically important acquired β-lactamase genes in addition to lineage-associated oxacillinases (Table S3). Both ST357 isolates carried *blaOXA-10*, and *blaVEB-1*, and one of the two additionally harbored *blaNDM-1*. All six ST235 isolates carried *blaOXA-488* together with *blaVEB-1*, and three of these also carried *blaVIM-2*. The multidrug-resistant ST654 isolate carried *blaOXA-396* together with *blaNDM-1*. Thus, despite the overall genomic diversity of the collection, multidrug-resistance and acquired β-lactamase determinants were concentrated within a small subset of clinically important high-risk clones, providing the key clinical context for subsequent analysis of tailocin activity.

Comparison of phenotypic antibiotic susceptibility with genotypic predictions from ResFinder showed incomplete concordance across the collection (Table S3). In particular, intrinsic or lineage-associated genes such as *blaPAO* contributed to overprediction of resistance in phenotypically susceptible isolates, as for ceftazidime and cefepime, highlighting the limitations of genotype-only prediction for *P. aeruginosa* in this dataset. Detailed phenotypic and genotypic comparisons are provided in Table S3.

### Clinical isolates encode diverse R-type and F-type tailocins

To define tailocin repertoires in this collection, we examined the genomic region between *trpE* and *trpG*, which contains the R-type and F-type tailocin loci in *P. aeruginosa* (42). Comparison of this region across all 48 sequenced isolates showed that every isolate encoded at least one tailocin cluster. Overall, 32/48 (66.67%) isolates carried only R-type tailocins, 3/48 (6.25%) carried only F-type tailocins, and 13/48 (27.08%) carried both R-type and F-type tailocins. In three isolates (CHRF_PA_028, CHRF_PA_048, and CHRF_PA_053, all belonging to ST235), that contained only R-type tailocins, the *trpE-trpG* interval was 64,425 nucleotides rather than the ∼19,000 nucleotides typical of the collection containing only one R-type tailocin, owing to an insertion situated between the *trpE*-proximal shared region and the R-type tailocin cluster (*pyoR1*). The insertion was similar in nucleotide sequence across all three genomes and contained 46-47 open reading frames. Functional annotation of these ORFs by Prokka and BLASTp showed an integrative conjugative element (ICE), such as PAPI-1 and the ICEclc family, which mobilize virulence determinants, heavy-metal and antibiotic resistance genes, and anti-phage defense systems (51–53). The insertion does not disrupt the R-type tailocin cluster, which remained intact and classifiable as R5 in all three genomes.

We next subtyped the tailocins by focusing on previously defined variable regions associated with tailocin specificity. To date, 5 R-type tailocins (R1-R5) and 12 F-type tailocins (F1-F12) have been defined based on their tail fiber specificity genes (12). Following previous work, for R-type tailocins, we analyzed the *pyoR6* and *pyoR7* regions, which encode the tail fiber and tail fiber chaperone and are known to distinguish R-subtypes. For F-type tailocins, we analyzed the region from *pyoF10* to genes upstream of *trpG*, which includes central fiber and specificity determinant genes and maximum likelihood trees were generated using protein sequences from this region (Figure 2A and 2B).

**Figure 2.**
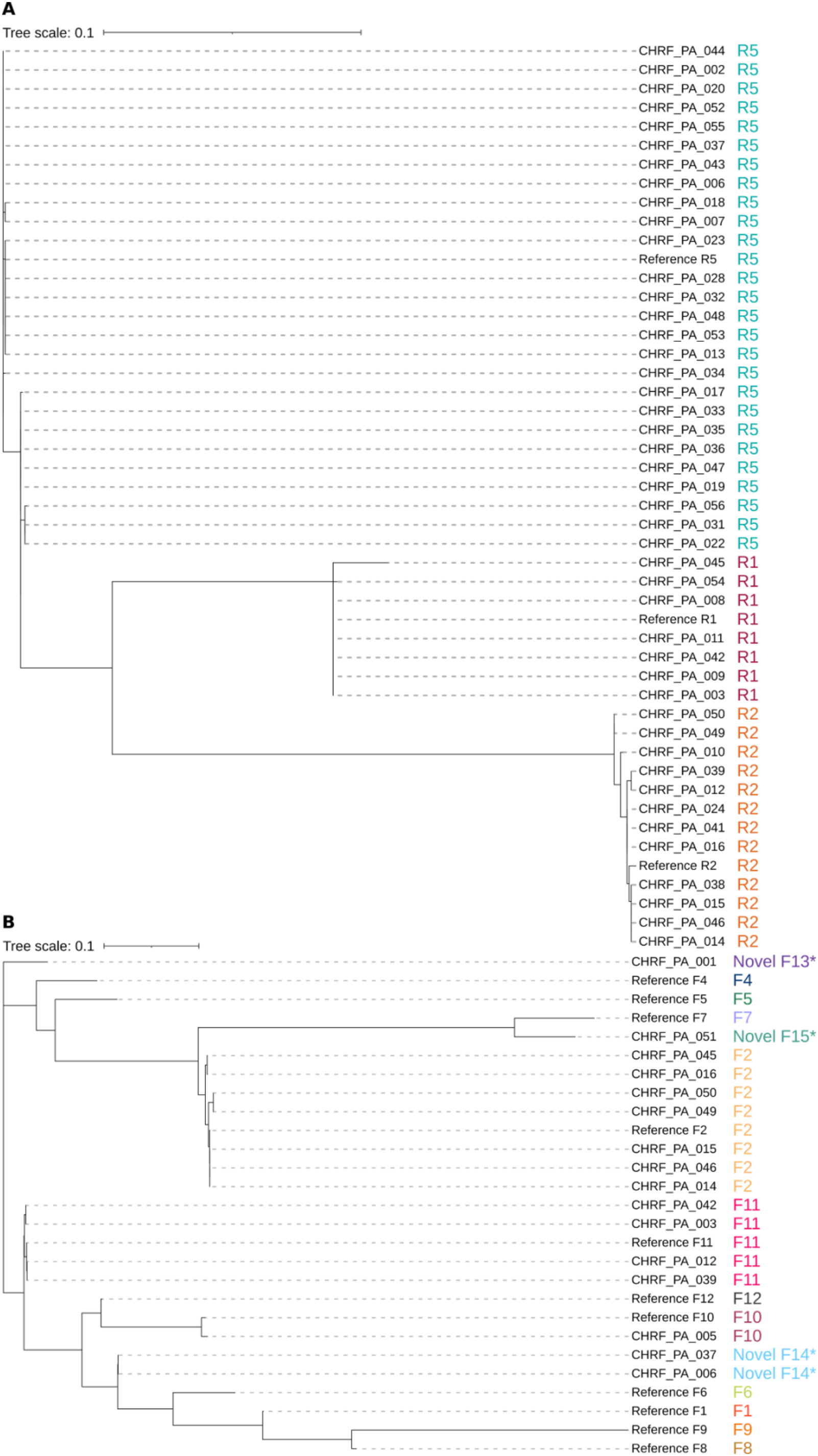
Phylogenetic analysis of R-type and F-type tailocins identified in 48 invasive *Pseudomonas aeruginosa* isolates. **(A)** Maximum likelihood phylogeny of R-type tailocins inferred from the amino acid sequences of the variable *pyoR6* and *pyoR7* regions, which encode the tail fiber and tail fiber chaperone. The right-hand column adjacent to the isolate names indicates subtype assignment and shows three R-type groups in the collection, R1, R2, and R5, together with the corresponding reference sequences. **(B)** Maximum likelihood phylogeny of F-type tailocins inferred from the amino acid sequences of the variable region spanning *pyoF10* to the genes immediately upstream of *trpG*, which includes tail tip, central fiber, and predicted specificity determinant genes. Reference sequences representing F1, F2, and F4 to F12 were included; no sequenced representative is currently available for F3, which was originally defined on the basis of killing specificity alone. The right-hand column adjacent to the isolate names indicates subtype assignment and shows the diversity of F-type tailocins identified in the collection, including previously defined subtypes and three previously undescribed subtypes, novel F13, novel F14, and novel F15, marked with asterisks.

Among R-type tailocins, three subtypes were identified: R1, R2, and R5 (Figure 2A). R5 was the most prevalent and was present in 26/48 (54.17%) isolates, whereas R1 and R2 were each found in 7/48 (14.58%) and 12/48 (25%) isolates, respectively. F-type tailocins were less common but more diverse (Figure 2B). Three isolates carried an F-type tailocin only, one of which is F10, and the other two did not match any previous subtypes. The remaining 13 isolates carried R- and F-type tailocins in combination. The most common combination was R2 F2, found in 6 isolates. Three other combinations, R1 F11, R2 F11, and R5 with a third previously undescribed F-type tailocin, were each found in 2 isolates, whereas R1 F2 was present in 1 isolate.

### Three previously undescribed F-type tailocins expand known tailocin diversity

The F-type tailocin of one isolate, CHRF_PA_001, formed a distinct branch separate from all the remaining F-type tailocins; similarly, F-type tailocins in CHRF_PA_006 and CHRF_PA_037 clustered together, but were distinct from the remaining. In addition, the F-type tailocin of CHRF_PA_051 clustered with Reference F7, but the two appeared to diverge from their most recent common ancestor, indicating that there may be a third F-type pyocin subtype in our strain collection. To conduct in depth bioinformatic analysis, we designated the tailocin in CHRF_PA_001 as F13, the shared tailocin in CHRF_PA_006 and CHRF_PA_037 as F14, and CHRF_PA_051 as F15 (see Text S1).

To define the architecture of these three subtypes, we compared the full F-type tailocin gene clusters of F13, F14, and F15 with the well-characterized F2 tailocin of the reference strain PAO1. Protein sequences from each gene were extracted and compared by BLASTp, and the resulting similarities were visualized across the cluster (Figure 3). F13 – F15 tailocins retain a highly conserved structural backbone, with greater than 90% amino acid identity to PAO1 F2 across pyoF1 to pyoF10. These genes encode the core structural components of the F-type tailocin, including the tail tube (*pyoF2*), tape measure chaperones (*pyoF3* and *pyoF4*), the tape measure protein (*pyoF5*), tail tip proteins (*pyoF6* to *pyoF9*), and the central tail fiber (*pyoF10*). However, divergence was observed in the predicted specificity region (Figure 3; Figure S1). In F13, neither *pyoF11* nor *pyoF12* showed detectable similarity to the corresponding genes of PAO1 F2, and these regions also lacked identity to most other reference F-type tailocins, including F1, F7, F8, and F9. When compared across all reference F-type tailocins, *pyoF11* of F13 showed its highest similarity to F11, with 62% pairwise identity, whereas *pyoF12* showed a maximum of 41% identity to F12. F14 showed a distinct but related pattern. Its *pyoF11* also lacked similarity to PAO1 F2, whereas *pyoF12* retained only 28% identity to PAO1 F2. In contrast, when compared with other reference subtypes, F14 showed 99% identity in *pyoF11* to F11 and 100% identity in *pyoF12* to F12. A different arrangement of genes was observed in F15, which lacked *pyoF11* and at the position of *pyoF12*, there was a relatively smaller gene with no detectable similarity to any of the reference sequences. Hence, it was categorized as a gene of unknown function.

**Figure 3.**
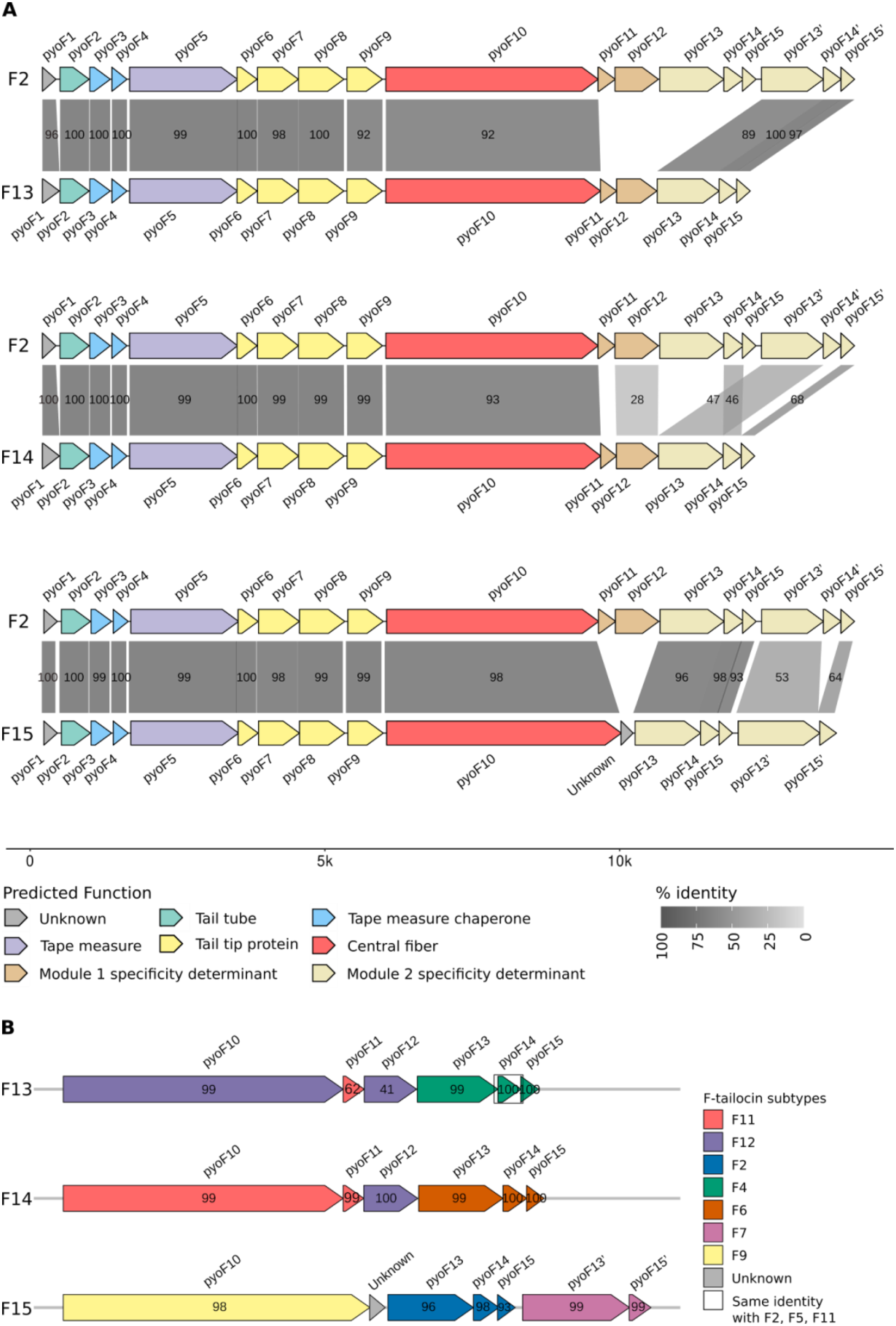
Comparison of F-type tailocin gene clusters of three previously undescribed tailocins, F13, F14, and F15 with the *P. aeruginosa* reference tailocin F2 and other reference tailocins. Arrows represent predicted genes and are labeled according to *pyoF* nomenclature (12). **(A)** In the PAO1 F2 reference cluster, two downstream specificity modules are present, which also seem to be present in the F15. However, F13 and F14 each contain a single corresponding region. Values shown within the shadowed region indicate percent amino acid identity to the corresponding PAO1 F2 protein. All three newly found tailocins retain strong similarity to F2 across the conserved structural backbone (*pyoF1* to *pyoF10*) but diverge in the predicted specificity region (*pyoF11* to *pyoF15*). **(B)** Mosaic structure of the specificity regions of the newly found F13, F14, and F15, compared with other reference tailocins. The numbers described are percentage similarity to the corresponding references. Image showing that the newly found tailocins are composed of recombining specificity regions of other tailocins, where the *p*yoF11 and *p*yoF12 of F13 showed distinct variance in similarities.

Additional diversity was observed downstream of *pyoF12* in the receptor-binding region comprising *pyoF13*, *pyoF14*, and *pyoF15*. In PAO1 F2, this three gene module is present as two closely related copies, denoted *pyoF13-pyoF15* and *pyoF13′-pyoF15′* (module 1 and module 2, Figure 3A). F13 showed high similarity to module 2 of PAO1 F2, with 89%, 100%, and 97% identity across *pyoF13’*, *pyoF14’*, and *pyoF15’*, respectively. F14 was more divergent from F2 in this region, with 47% and 46% identity to *pyoF13’* and *pyoF14* of F2 and 68% identity to *pyoF15′*. But similar to F2 of PAO1, the specificity determining region of module 2 of F15 was also divided into two groups. pyo13-pyo15 showed a pairwise similarity of >90% with the corresponding region of F2. Unlike F2, the second part of the specificity determining module 2 of F15 comprises *pyoF13’* and *pyoF15’* only, where *pyoF14’* is absent from the cluster. Sequence analysis showed that F15 tailocin is complete with no evidence of truncation at either side of the cluster, where the absence of *pyoF14’* only denotes module level variation. pyoF13’ and pyoF15’ shared pairwise identities of 53%, and 64%, respectively with the corresponding proteins of F2. Comparison across all reference F-type tailocins showed that these two proteins of F15 showed the highest similarity to pyoF13 and pyoF15 of F7 tailocin, both harboring 99% identity with each other.

The downstream putative receptor-binding modules of F13 and F14 were also most similar to those of F4 and F6 tailocins, respectively (Figure 3B). In both, pyoF13 shared 99% identity and pyoF14 and pyoF15 each shared 100% identity with the corresponding reference subtype. Thus, although all three novel tailocins retain the conserved structural backbone of F-type tailocins, their predicted specificity regions are assembled from different subtype-like components.

From this analysis, the novel F13, F14, and F15 do not appear to be simple derivatives of a single known F-type tailocin. Rather, they display mosaic architectures in which a conserved structural core is coupled to divergent specificity determinants. F14 most closely resembles a composite of F11-like, F12-like, and F6-like regions, whereas F13 combines an F4-like receptor-binding module with substantially more divergent *pyoF11* and *pyoF12* regions. F15 also showed a mosaic specificity-determining region composed of elements from both F2 and F7, while harboring unknown and divergent genes between pyoF10 and pyoF13. In each case, the mosaic can be resolved to a discrete module boundary. F14 comprises an F11 and F12-derived first module and an F6-derived receptor-binding module, each matching its donor subtype at 99% amino acid identity or higher. F15 comprises an F2-derived first module and an F7-derived receptor-binding module, matching their donors at 93% and 99% identity or higher, respectively. F13 differs from both in that only its receptor-binding module has a clear donor, F4, while the adjacent gene at the pyoF11 and pyoF12 positions matches its closest reference at approximately 62% and 41% identity and is therefore best described as novel rather than exchanged. This distinctive organization supports the classification of F13, F14, and F15 as three previously undescribed F-type tailocins and is consistent with diversification driven by recombination within the specificity-determining portion of the cluster.

### F2 and F13 tailocins exhibited activity against high-risk clone ST235

To assess tailocin activity across the collection, isolates representing 11 unique tailocin subtypes or tailocin subtype combinations were induced with mitomycin C. Initial replicate spot assays were performed using induced lysates to confirm reproducible killing activity, after which partially purified preparations were used for the final spot dilution assay against a panel of 35 *P. aeruginosa* isolates representing each unique sequence type identified among the 48 sequenced strains (Figure 4A). All tested strains were resistant to their own induced lysate or partially purified tailocins, consistent with self-immunity and serving as an internal negative control. Across the full panel, killing activity varied substantially by tailocin type, indicating marked differences in host range among the tailocins encoded by these clinical isolates.

**Figure 4.**
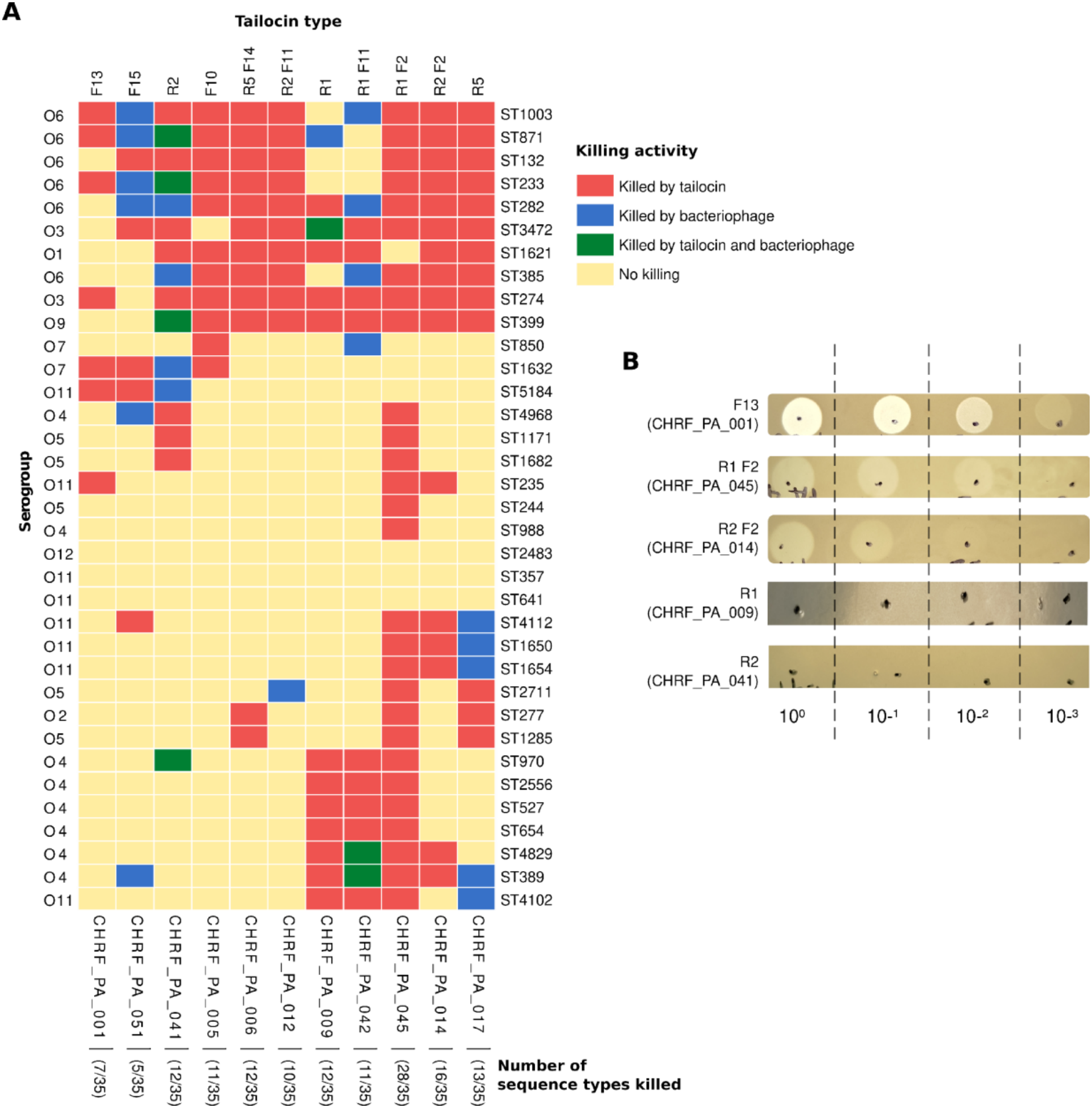
Functional activity of induced tailocin lysates against diverse *Pseudomonas aeruginosa* sequence types. **(A)** Heatmap showing killing spectra of 11 induced lysates representing unique tailocin subtypes or subtype combinations against 35 target isolates representing each unique sequence type identified in the study. Columns correspond to lysate producing isolates, with tailocin types indicated above each column. Rows correspond to target sequence types, with the corresponding serogroups indicated for each row. Red denotes killing attributed to tailocin activity, red cells marked with blue denotes clearing attributed to induced phage activity, green cells denote evidence of both tailocin and phage activity, and yellow denotes no detectable killing. **(B)** Spot dilution assay showing the activity of the F13, R1 F2, R2 F2, R1, and R2 tailocins against one ST235 isolate, CHRF_PA_013 from the collection and matched control conditions. Serial ten-fold dilutions of the spotted F13, R1 F2, and R2 F2 tailocins produced clear zones of inhibition on the ST235 lawns that diminished with dilution, consistent with tailocin-mediated killing, whereas R1 and R2 only tailocins were unable to kill the ST235.

R1 F2 combination showed the broadest activity and killed 28 sequence types. R2 F2 combination killed 16 sequence types, followed by R5, killing 13 sequence types. R1, R2, and the R5 F14 combination each killed 12 sequence types. F15 exhibited the narrowest activity among the F-type tailocins tested, killing only 5 sequence types out of 35, whereas F13 killed 7 sequence types. Among F-type tailocins, F10 showed the broadest activity, killing 11 unique sequence types. The three novel F-type tailocins described here were among the narrowest in the panel. Where a contributing subtype could also be tested, the mosaic tailocin’s killing was not broader than that subtype: F15, whose first module derives from F2, killed fewer sequence types than either F2-carrying lysate (R1 F2, 28 sequence types; R2 F2, 16 sequence types), and the R5 F14 combination killed 12 sequence types, no more than R5 alone (13 sequence types). No isolate in the collection encoded F4, F6, F7, or F12, or F2 and F11 alone, so the remaining contributing subtypes could not be assayed in parallel. Based on the killing activity of individual tailocins or tailocin combinations, a potential cocktail of F10 in combination with R1 plus F2, would likely kill the maximum number of sequence types tested, covering ∼88% (31/35) of the total sequence types from this study.

We next specifically examined activity against the six high-risk clones represented in the collection: ST233, ST235, ST244, ST277, ST357, and ST654. Susceptibility varied markedly across these lineages. ST233 was the most broadly susceptible and was killed by multiple tailocins, including R2, R5, F10, F13, R1 F2, R2 F2, R2 F11, and R5 F14. Three high-risk clones in our study, ST235, ST277, and ST654 were each killed by three different tailocins or combinations of them, including R1, R5, R1 F2, R1 F11, R2 F2, R5 F14, and F13. ST244 was only killed by the R1 F2 combination. In contrast, ST357 was resistant to all tested tailocins.

High-risk clone ST235 was susceptible to R1 F2, R2 F2, and F13 tailocins. Among the R1 F2 and R2 F2 combinations, F2 was present in all, indicating that F2 is likely responsible for the observed killing (Figure 4A). Consistent killing activity of these tested tailocins in lysates and partially purified forms in three biologically independent replicates confirmed this. F13 retained activity up to 1000-fold dilution, and F2 in combination remained active till 100-fold dilution (Figure 4B). Another high-risk clone ST233 was also shown susceptible to F13, which showed activity till 100-fold dilution. Overall F13 displayed a narrow host range specificity, with activity against 7 out of 35 STs tested, including high risk clones ST235 and ST233.

Next, we examined the association of tailocin activity with serogroups, specifically focusing on the novel F subtypes. F13 was active against O3, O6, O7 and O11 isolates, but not all isolates of these serogroups were susceptible. ST235 having O11 serogroup was susceptible to F13, whereas the other isolates of O11 serogroups were resistant to this tailocin. O3, O6 and O7 isolates also followed this pattern. F15 also killed isolates of the same four serogroups and showed similar partial coverage within each serogroup. Among the newly identified tailocins, isolates carrying F14 together with R5 had the broadest coverage, killing all O1, O2, O3, O6 and O9 isolates and one O5 isolate. However, R5 alone produced a nearly identical pattern and killed one additional O5 isolate. The receptor for F14 may be absent from our isolate panel.

## DISCUSSION

In this study, we characterized 48 invasive pediatric bloodstream isolates of *Pseudomonas aeruginosa* collected across four hospitals in Bangladesh using whole genome sequencing together with functional assays to define their population structure, antimicrobial resistance profiles, and tailocin repertoires. The isolates were genetically diverse, comprising 35 sequence types, but multidrug resistance was concentrated within a small number of high-risk clones, particularly ST235. All isolates encoded at least one tailocin cluster, and we identified three previously undescribed F-type tailocins, F13, F14, and F15. Notably, preparations from an F13-encoding isolate exhibited a narrow killing spectrum against all six ST235 strains in our collection. Overall, our findings expand current understanding of tailocin diversity in clinical *P. aeruginosa* and highlight the potential of naturally occurring antibacterial systems with selective activity against high-risk clones.

Although most isolates were susceptible to the antibiotics tested, the nine multidrug-resistant isolates in our collection belonged to high-risk clones, including ST235, ST357, and ST654. This is consistent with previous studies showing multidrug resistance in *P. aeruginosa* is concentrated within a limited number of successful high-risk lineages that combine broad dissemination with the ability to accumulate horizontally acquired resistance determinants (54, 55). In our collection, these included the β-lactamase genes *blaVEB-1*, *blaVIM-2*, and *blaNDM-1*. ST235 was the most frequently identified high-risk clone, and to our knowledge, has not been previously reported from Bangladesh. Earlier studies from the country described other high-risk clones, including ST357 (18), ST244 (19), and ST664 (20), primarily from wound infections and hospital wastewater. The detection of 35 sequence types among 48 isolates, including five newly assigned sequence types, also highlights the substantial genetic diversity of invasive pediatric *P. aeruginosa* infection in this collection, reinforcing the importance of genomic surveillance for identifying high-risk clones and understanding their antimicrobial resistance profiles in underrepresented settings.

All 48 isolates encoded at least one tailocin cluster, consistent with the widespread distribution of these antibacterial systems in *P. aeruginosa*. Most encoded R-type tailocins, while a smaller subset carried F-type tailocins, and 13 isolates encoded both. Tailocins are thought to contribute to bacterial competition, with their diversity shaped in part by selection and recombination within specificity-determining regions (56, 57). The three previously undescribed F-type tailocins, F13, F14, and F15 identified here further illustrate this diversity. Although their structural backbone (*pyoF1* to *pyoF10)* was highly conserved, large variations occurred within the *pyoF11* to *pyoF15*, which encodes proteins associated with target recognition and specificity. F14 contained regions resembling multiple previously described F-types, whereas F13 combined an F4-like receptor-binding module with divergent upstream specificity-associated proteins. F15 similarly exhibited a mosaic organization involving regions related to F2 and F7. These architectures are consistent with modular recombination contributing to F-type tailocin diversification while preserving the conserved structural machinery required for particle assembly (12). Interestingly, the mosaic F13 and F15 systems were associated with relatively narrow killing spectra, suggesting that recombination may redirect target specificity rather than necessarily broaden host range. However, the absence of direct comparisons with most parental subtypes and differences in tailocin titres limit conclusions about the effects of recombination on killing breadth.

One of the notable findings of this study was the selective activity of preparations associated with F2 and F13 against ST235 high-risk clones. Although the F13-associated preparations killed only 7 of the 35 STs tested, activity was observed against all six ST235 isolates in our collection. This suggests that narrow-spectrum antibacterial activity may be particularly valuable when directed against clinically important lineages. The consistent susceptibility of ST235 isolates also raises the possibility that these bacteria share cell-surface characteristics that facilitate recognition by F13. Tailocin susceptibility In *P. aeruginosa* is strongly influenced by lipopolysaccharide and O-antigen structure (45), and related work in other *Pseudomonas* species has reinforced the importance of surface polysaccharides (58). However, susceptibility is not determined by O-antigen alone, and recent work has emphasized that tailocin sensitivity reflects a more complex interaction between receptor availability, shielding, and lineage-specific cell surface architecture (49, 59, 60). Our findings are consistent with that complexity, as killing patterns were not fully explained by O-serogroup alone. Furthermore, the activity of F2-containing preparations against ST235 suggests that different F-type specificity architectures may recognize this lineage, although whether they interact with the same receptor remains unknown. Identifying the molecular determinants of ST235 susceptibility will be important for understanding the observed specificity and evaluating the potential of these tailocins as targeted antibacterials.

The selective killing observed in this study supports further investigation of naturally occurring tailocins as precision antimicrobial candidates. Unlike bacteriophages, tailocins do not replicate in their target cells, potentially allowing greater control over their antibacterial activity. Previous studies have demonstrated the potential of R-type tailocins in experimental infection models and through engineering approaches that modify their target specificity (14, 61–64). However, considerably less is known about the activity and therapeutic potential of F-type systems. Our findings identify F13 as a potentially useful candidate for further mechanistic characterization, particularly given its activity against ST235. In addition, combining the observed killing spectra of R1, F2, and F10 predicted coverage of 31 of the 35 STs represented in our collection, suggesting that mixtures of tailocins with complementary specificities could provide broader coverage than individual preparations.

Several limitations should frame interpretation of our findings. First, the killing assays were performed using induced and partially purified lysates rather than fully purified tailocins. Although serial dilution patterns supported tailocin-mediated killing and helped distinguish this activity from stable phage plaque formation, we cannot fully exclude contributions from other lysate components. Second, because only a single representative isolate was tested for each novel tailocin subtype (F13, F14, and F15), we cannot yet distinguish tailocin-intrinsic activity from isolate-specific effects; testing lysates from additional isolates encoding the same subtype, where available, would help confirm that the observed activity is a general feature of each subtype rather than of the single isolate tested. Third, the number of isolates within each sequence type was limited. Fourth, lysate and partially purified tailocin preparations were not normalized to a common particle concentration before comparing killing spectra, so differences in relative potency across preparations could influence the apparent host range of a given tailocin; this is an important caveat when ranking tailocins by the number of sequence types killed. Fifth, the surface receptor(s) recognized by F13 and the molecular basis of its ST235-specific activity remain undefined; direct receptor identification, for example by selecting and sequencing resistant mutants, would substantiate the serogroup-based inference presented here. Larger collections from South Asia and beyond will be needed to determine how broadly F13 activity tracks with ST235 and whether F14, F15 or other rare F-type tailocins show equally informative lineage-restricted activity.

Despite these limitations, this study contributes to several advances. It provides the largest sequenced set of invasive pediatric *P. aeruginosa* isolates from Bangladesh, places their antimicrobial resistance and clone structure within a global high-risk clone framework, expands known F-type tailocin diversity through the description of F13, F14, and F15, and identifies tailocins with potent bactericidal activity against ST235. More broadly, these findings support the idea that naturally occurring tailocins in clinical populations are not merely ecological curiosities, but a reservoir of highly specific antibacterial functions that may be harnessed for future precision antimicrobial strategies. In settings where multidrug-resistant high-risk clones continue to spread and conventional treatment options remain limited, defining such lineage-restricted killing systems is a meaningful step toward targeted alternatives to broad-spectrum antibiotic therapy. Building on these findings, structural modeling of the divergent pyoF11-pyoF15 specificity regions, direct identification of the receptor(s) recognized by F13, and screening of global ST235 strains would clarify how generalizable this clone-specific killing is beyond our collection and would help move F13 toward preclinical development.

## Acknowledgements

We thank Shuborno Islam and Rathindranath Kabiraj for their assistance and support during the laboratory work. We also thank Hakka Naziat and Sadnane Hussain Pranto for their comments on the manuscript. Also, we want to acknowledge International Vaccine Institute (IVI), Seoul, Republic of Korea (www.ivi.int), for their support throughout this study.

## Author contributions

Conceptualization: SS. Methodology: SS, YH. Investigation: HS, NT, DCD, MDK. Formal analysis: HS, NT, YH, SS. Data curation: HS, NT, AMT, RSR. Visualization: HS, NT. Writing – original draft: HS, NT. Writing – review and editing: HS, NT, DCD, MDK, AMT, RSR, HR, SN, MH, MSI, MS, RM, MMZI, MMaH, MMoH, ASMNUA, SKS, YH, SS. Supervision: SS, YH, SKS. Funding acquisition: SS, SKS. All authors read and approved the final manuscript.

## Data availability

Whole-genome sequencing reads for all 48 isolates have been deposited in the European Nucleotide Archive (ENA) under project accession PRJEB88939. All other data supporting the findings of this study are available in the article and its supplementary material.

## Supplemental material

Text S1: Comparison of F-type tailocin nomenclature with previously published subtype assignments. Table S1: Sample ID, accession ID, collection site, patient age, MLST, sequencing site, genome coverage and mean genome depth for the 48 sequenced *P. aeruginosa* isolates Table S2: Disc diffusion zone diameters and antibiogram of the *P. aeruginosa* isolates (n=48) Table S3: Interpreted antimicrobial susceptibility results and ResFinder-predicted resistance genes for all isolates. Fig S1: Comparison of the F-type tailocin specificity regions of three previously undescribed tailocins (F13, F14 and F15) with their respective reference tailocins. Text S2: Amino acid sequences of the specificity-determining regions of tailocins F13, F14 and F15.

## References

1. Elfadadny A, Ragab RF, AlHarbi M, Badshah F, Ibáñez-Arancibia E, Farag A, Hendawy AO, De Los Ríos-Escalante PR, Aboubakr M, Zakai SA, Nageeb WM. 2024. Antimicrobial resistance of Pseudomonas aeruginosa: navigating clinical impacts, current resistance trends, and innovations in breaking therapies. Front Microbiol 15.

2. Nayar G, Darley ESR, Hammond F, Matthews S, Turton J, Wach R. 2018. Does screening neonates in the neonatal intensive care unit for Pseudomonas aeruginosa colonization help prevent infection? J Hosp Infect 100:54–59.

3. Horcajada JP, Montero M, Oliver A, Sorlí L, Luque S, Gómez-Zorrilla S, Benito N, Grau S. 2019. Epidemiology and Treatment of Multidrug-Resistant and Extensively Drug-Resistant Pseudomonas aeruginosa Infections. Clin Microbiol Rev 32:e00031–19.

4. De Oliveira DMP, Forde BM, Kidd TJ, Harris PNA, Schembri MA, Beatson SA, Paterson DL, Walker MJ. 2020. Antimicrobial Resistance in ESKAPE Pathogens. Clin Microbiol Rev 33:e00181–19.

5. Tacconelli E, Carrara E, Savoldi A, Harbarth S, Mendelson M, Monnet DL, Pulcini C, Kahlmeter G, Kluytmans J, Carmeli Y, Ouellette M, Outterson K, Patel J, Cavaleri M, Cox EM, Houchens CR, Grayson ML, Hansen P, Singh N, Theuretzbacher U, Magrini N, WHO Pathogens Priority List Working Group. 2018. Discovery, research, and development of new antibiotics: the WHO priority list of antibiotic-resistant bacteria and tuberculosis. Lancet Infect Dis 18:318–327.

6. WHO bacterial priority pathogens list, 2024: Bacterial pathogens of public health importance to guide research, development and strategies to prevent and control antimicrobial resistance. https://www.who.int/publications/i/item/9789240093461. Retrieved 5 June 2024.

7. Moon K, Coxon C, Årdal C, Botgros R, Djebara S, Durno L, Fiore CR, Perrin J-B, Dixon DM, Cavaleri M. 2025. Considerations and perspectives on phage therapy from the transatlantic taskforce on antimicrobial resistance. Nat Commun 16:10883.

8. Qian Y, Zhu Z, Zhu J, Chen L, Du H. 2025. Phage therapy: Innovative approaches for refractory pulmonary infections. Virus Res 361:199649.

9. Kapoor A, Mudaliar SB, Bhat VG, Chakraborty I, Prasad ASB, Mazumder N. 2024. Phage therapy: A novel approach against multidrug-resistant pathogens. 3 Biotech 14:256.

10. Scholl D. 2017. Phage Tail–Like Bacteriocins. Annu Rev Virol 4:453–467.

11. Blasco L, De Aledo MG, Ortiz-Cartagena C, Blériot I, Pacios O, López M, Fernández-García L, Barrio-Pujante A, Hernández-Garcia M, Cantón R, Tomás M. 2023. Study of 32 new phage tail-like bacteriocins (pyocins) from a clinical collection of Pseudomonas aeruginosa and of their potential use as typing markers and antimicrobial agents. Sci Rep 13:117.

12. Saha S, Ojobor CD, Li ASC, Mackinnon E, North OI, Bondy-Denomy J, Lam JS, Ensminger AW, Maxwell KL, Davidson AR. 2023. F-Type Pyocins Are Diverse Noncontractile Phage Tail-Like Weapons for Killing Pseudomonas aeruginosa. J Bacteriol 205:e00029–23.

13. Williams SR, Gebhart D, Martin DW, Scholl D. 2008. Retargeting R-Type Pyocins To Generate Novel Bactericidal Protein Complexes. Appl Environ Microbiol 74:3868–3876.

14. Ritchie JM, Greenwich JL, Davis BM, Bronson RT, Gebhart D, Williams SR, Martin D, Scholl D, Waldor MK. 2011. An Escherichia coli O157-Specific Engineered Pyocin Prevents and Ameliorates Infection by E. coli O157:H7 in an Animal Model of Diarrheal Disease. Antimicrob Agents Chemother 55:5469–5474.

15. Saharman YR, Karuniawati A, Severin JA, Verbrugh HA. 2021. Infections and antimicrobial resistance in intensive care units in lower-middle income countries: a scoping review. Antimicrob Resist Infect Control 10:22.

16. Salleh MZ, Zuraina NMNN, Deris ZZ, Mohamed Z. 2025. Current trends in the epidemiology of multidrug-resistant and beta-lactamase-producing Pseudomonas aeruginosa in Asia and Africa: a systematic review and meta-analysis. PeerJ 13:e18986.

17. Reynolds D, Kollef M. 2021. The Epidemiology and Pathogenesis and Treatment of Pseudomonas aeruginosa Infections: An Update. Drugs 81:2117–2131.

18. Mondol SM, MdR I, Rakhi NN, Shakil SK, Islam I, Mustary JF, Amiruzzaman SHMd, Gomes DJ, MdM R. 2024. Unveiling a high-risk epidemic clone (ST 357) of ‘Difficult to Treat Extensively Drug-Resistant’ (DT-XDR) Pseudomonas aeruginosa from a burn patient in Bangladesh: A resilient beast revealing coexistence of four classes of beta lactamases. J Glob Antimicrob Resist 36:83–95.

19. Hoque MN, Jahan MI, Hossain MA, Sultana M. 2022. Genomic diversity and molecular epidemiology of a multidrug-resistant Pseudomonas aeruginosa DMC30b isolated from a hospitalized burn patient in Bangladesh. J Glob Antimicrob Resist 31:110–118.

20. Khan MAS, Nahid ZI, Miah MI, Rahman SR. 2022. Draft genome analysis of a multidrug-resistant Pseudomonas aeruginosa CMPL223 from hospital wastewater in Dhaka, Bangladesh. J Glob Antimicrob Resist 30:237–240.

21. Del Barrio-Tofiño E, López-Causapé C, Oliver A. 2020. Pseudomonas aeruginosa epidemic high-risk clones and their association with horizontally-acquired β-lactamases: 2020 update. Int J Antimicrob Agents 56:106196.

22. Oliver A, Mulet X, López-Causapé C, Juan C. 2015. The increasing threat of Pseudomonas aeruginosa high-risk clones. Drug Resist Updat 21–22:41–59.

23. Treepong P, Kos VN, Guyeux C, Blanc DS, Bertrand X, Valot B, Hocquet D. 2018. Global emergence of the widespread Pseudomonas aeruginosa ST235 clone. Clin Microbiol Infect 24:258–266.

24. Talat A, Khan F, Khan AU. 2024. Genome analyses of colistin-resistant high-risk blaNDM-5 producing Klebsiella pneumoniae ST147 and Pseudomonas aeruginosa ST235 and ST357 in clinical settings. BMC Microbiol 24:174.

25. Takahashi T, Tada T, Shrestha S, Hishinuma T, Sherchan JB, Tohya M, Kirikae T, Sherchand JB. 2021. Molecular characterisation of carbapenem-resistant Pseudomonas aeruginosa clinical isolates in Nepal. J Glob Antimicrob Resist 26:279–284.

26. Choi HJ, Kim MH, Cho MS, Kim BK, Kim JY, Kim C, Park DS. 2013. Improved PCR for identification of Pseudomonas aeruginosa. Appl Microbiol Biotechnol 97:3643–3651.

27. Clinical and Laboratory Standards Institute (CLSI). 2026. Performance Standards for Antimicrobial Susceptibility Testing. M100. Clinical and Laboratory Standards Institute (CLSI), USA.

28. Chen S, Zhou Y, Chen Y, Gu J. 2018. fastp: an ultra-fast all-in-one FASTQ preprocessor. Bioinformatics 34:i884–i890.

29. Wick RR, Judd LM, Gorrie CL, Holt KE. 2017. Unicycler: Resolving bacterial genome assemblies from short and long sequencing reads. PLOS Comput Biol 13:e1005595.

30. Li H, Durbin R. 2009. Fast and accurate short read alignment with Burrows–Wheeler transform. Bioinformatics 25:1754–1760.

31. Li H, Handsaker B, Wysoker A, Fennell T, Ruan J, Homer N, Marth G, Abecasis G, Durbin R. 2009. 1000 Genome Project Data Processing Subgroup. Seq AlignmentMap Format SAMtools Bioinforma 25:2078–2079.

32. Danecek P, Bonfield JK, Liddle J, Marshall J, Ohan V, Pollard MO, Whitwham A, Keane T, McCarthy SA, Davies RM, Li H. 2021. Twelve years of SAMtools and BCFtools. GigaScience 10:giab008.

33. Arndt D, Grant JR, Marcu A, Sajed T, Pon A, Liang Y, Wishart DS. 2016. PHASTER: a better, faster version of the PHAST phage search tool. Nucleic Acids Res 44:W16–W21.

34. Croucher NJ, Page AJ, Connor TR, Delaney AJ, Keane JA, Bentley SD, Parkhill J, Harris SR. 2015. Rapid phylogenetic analysis of large samples of recombinant bacterial whole genome sequences using Gubbins. Nucleic Acids Res 43:e15.

35. Kozlov AM, Darriba D, Flouri T, Morel B, Stamatakis A. 2019. RAxML-NG: a fast, scalable and user-friendly tool for maximum likelihood phylogenetic inference. Bioinformatics 35:4453–4455.

36. Jolley KA, Bray JE, Maiden MCJ. 2018. Open-access bacterial population genomics: BIGSdb software, the PubMLST.org website and their applications. Wellcome Open Res 3:124.

37. Bortolaia V, Kaas RS, Ruppe E, Roberts MC, Schwarz S, Cattoir V, Philippon A, Allesoe RL, Rebelo AR, Florensa AF, Fagelhauer L, Chakraborty T, Neumann B, Werner G, Bender JK, Stingl K, Nguyen M, Coppens J, Xavier BB, Malhotra-Kumar S, Westh H, Pinholt M, Anjum MF, Duggett NA, Kempf I, Nykäsenoja S, Olkkola S, Wieczorek K, Amaro A, Clemente L, Mossong J, Losch S, Ragimbeau C, Lund O, Aarestrup FM. 2020. ResFinder 4.0 for predictions of phenotypes from genotypes. J Antimicrob Chemother 75:3491–3500.

38. Thrane SW, Taylor VL, Lund O, Lam JS, Jelsbak L. 2016. Application of Whole-Genome Sequencing Data for O-Specific Antigen Analysis and In Silico Serotyping of Pseudomonas aeruginosa Isolates. J Clin Microbiol 54:1782–1788.

39. Petit III RA. 2024. pasty: A tool easily taken advantage of for in silico serogrouping of Pseudomonas aeruginosa isolates (2.2.1). GitHub.

40. Petit III RA. camlhmp: Classification through yAML Heuristic Mapping Protocol. GitHub.

41. Camacho C, Coulouris G, Avagyan V, Ma N, Papadopoulos J, Bealer K, Madden TL. 2009. BLAST+: architecture and applications. BMC Bioinformatics 10:421.

42. Nakayama K, Takashima K, Ishihara H, Shinomiya T, Kageyama M, Kanaya S, Ohnishi M, Murata T, Mori H, Hayashi T. 2000. The R-type pyocin of Pseudomonas aeruginosa is related to P2 phage, and the F-type is related to lambda phage. Mol Microbiol 38:213–231.

43. Seemann T. 2014. Prokka: rapid prokaryotic genome annotation. Bioinformatics 30:2068–2069.

44. Bouras G, Nepal R, Houtak G, Psaltis AJ, Wormald P-J, Vreugde S. 2023. Pharokka: a fast scalable bacteriophage annotation tool. Bioinformatics 39:btac776.

45. Köhler T, Donner V, van Delden C. 2010. Lipopolysaccharide as shield and receptor for R-pyocin-mediated killing in Pseudomonas aeruginosa. J Bacteriol 192:1921–1928.

46. Minh BQ, Schmidt HA, Chernomor O, Schrempf D, Woodhams MD, von Haeseler A, Lanfear R. 2020. IQ-TREE 2: New Models and Efficient Methods for Phylogenetic Inference in the Genomic Era. Mol Biol Evol 37:1530–1534.

47. Hackl T, Ankenbrand M, Adrichem B van, Wilkins D, Haslinger K. 2024. gggenomes: effective and versatile visualizations for comparative genomics. arXiv:2411.13556. arXiv 10.48550/arXiv.2411.13556.

48. David Wilkins. 2026. gggenes: Draw Gene Arrow Maps in “ggplot2.”

49. Carim S, Azadeh AL, Kazakov AE, Price MN, Walian PJ, Lui LM, Nielsen TN, Chakraborty R, Deutschbauer AM, Mutalik VK, Arkin AP. 2021. Systematic discovery of pseudomonad genetic factors involved in sensitivity to tailocins. ISME J 15:2289–2305.

50. Magiorakos A-P, Srinivasan A, Carey RB, Carmeli Y, Falagas ME, Giske CG, Harbarth S, Hindler JF, Kahlmeter G, Olsson-Liljequist B, Paterson DL, Rice LB, Stelling J, Struelens MJ, Vatopoulos A, Weber JT, Monnet DL. 2012. Multidrug-resistant, extensively drug-resistant and pandrug-resistant bacteria: an international expert proposal for interim standard definitions for acquired resistance. Clin Microbiol Infect 18:268–281.

51. Diversity and evolution of an abundant ICEclc family of integrative and conjugative elements in Pseudomonas aeruginosa. mSphere.

52. Dangla-Pélissier G, Roux N, Schmidt V, Chambonnier G, Ba M, Sebban-Kreuzer C, de Bentzmann S, Giraud C, Bordi C. 2021. The horizontal transfer of Pseudomonas aeruginosa PA14 ICE PAPI-1 is controlled by a transcriptional triad between TprA, NdpA2 and MvaT. Nucleic Acids Res 49:10956–10974.

53. Santos AM, Camargo CH, Yamada AY, Campos KR, Sacchi CT, Vila MMDC, Balcão VM. 2026. Resistome, virulome and phage defense systems of a hypervirulent XDR Pseudomonas aeruginosa ST357. Acad Mol Biol Genomics 3.

54. Flores-Vega VR, Partida-Sanchez S, Ares MA, Ortiz-Navarrete V, Rosales-Reyes R. 2025. High-risk Pseudomonas aeruginosa clones harboring β-lactamases: 2024 update. Heliyon 11.

55. Oliver A, Rojo-Molinero E, Arca-Suarez J, Beşli Y, Bogaerts P, Cantón R, Cimen C, Croughs PD, Denis O, Giske CG, Graells T, Daniel Huang T-D, Iorga BI, Karatuna O, Kocsis B, Kronenberg A, López-Causapé C, Malhotra-Kumar S, Martínez LM, Mazzariol A, Meyer S, Naas T, Notermans DW, Oteo-Iglesias J, Pedersen T, Pirš M, Poeta P, Poirel L, Pournaras S, Sundsfjord A, Szabó D, Tambić-Andrašević A, Vatcheva-Dobrevska R, Vitkauskienė A, Jeannot K, ESGARS-ISARPAE members. 2024. Pseudomonasaeruginosa antimicrobial susceptibility profiles, resistance mechanisms and international clonal lineages: update from ESGARS-ESCMID/ISARPAE Group. Clin Microbiol Infect Off Publ Eur Soc Clin Microbiol Infect Dis 30:469–480.

56. Backman T, Burbano HA, Karasov TL. 2024. Tradeoffs and constraints on the evolution of tailocins. Trends Microbiol 32:1084–1095.

57. Ibarguren C, Bleriot I, Blasco L, Fernández-García L, Ortiz-Cartagena C, Arman L, Barrio-Pujante A, Rodríguez OM, García-Contreras R, Wood TK, Tomás M. 2025. The world of phage tail-like bacteriocins: State of the art and biotechnological perspectives. Microbiol Res 295:128121.

58. Heiman CM, Maurhofer M, Calderon S, Dupasquier M, Marquis J, Keel C, Vacheron J. 2022. Pivotal role of O-antigenic polysaccharide display in the sensitivity against phage tail-like particles in environmental Pseudomonas kin competition. ISME J 16:1683–1693.

59. Mei M, Estrada I, Diggle SP, Goldberg JB. 2025. R-pyocins as targeted antimicrobials against Pseudomonas aeruginosa. Npj Antimicrob Resist 3:17.

60. Estrada I, Smith P, Mei M, Goldberg JB, Diggle SP. 2025. Microbial Primer: The R-pyocins of Pseudomonas aeruginosa. Microbiology 171:001640.

61. McCaughey LC, Ritchie ND, Douce GR, Evans TJ, Walker D. 2016. Efficacy of species-specific protein antibiotics in a murine model of acute Pseudomonas aeruginosa lung infection. Sci Rep 6:30201.

62. Dams D, Pas C, Latka A, Drulis-Kawa Z, Fieseler L, Briers Y. 2025. A VersaTile Approach to Reprogram the Specificity of the R2-Type Tailocin Towards Different Serotypes of Escherichia coli and Klebsiella pneumoniae. Antibiotics 14.

63. Gao Y, Wei J, Pu L, Fu S, Xing X, Zhang R, Jin F. 2023. Remotely Controllable Engineered Bacteria for Targeted Therapy of Pseudomonas aeruginosa Infection. ACS Synth Biol 12:1961–1971.

64. Alqahtani A, Kopel J, Hamood A. 2022. The In Vivo and In Vitro Assessment of Pyocins in Treating Pseudomonas aeruginosa Infections. Antibiotics 11:1366.

