## Supplementary information for "Novel F-type tailocin in pediatric bloodstream isolates of *Pseudomonas aeruginosa* selectively kills a globally disseminated high-risk clone"

**Contents**

Text S1. Comparison of F-type tailocin nomenclature with previously published subtype assignments............................................................................................................................	2

Fig S1. Comparison of the F-type tailocin specificity regions of three previously undescribed tailocins (F13, F14 and F15) with their respective reference tailocins.............................….4

Text S2. Amino acid sequences of the specificity-determining regions of tailocins F13, F14 and F15.....................................................................................................................................….6

### Text S1. Comparison of F-type tailocin nomenclature with previously published subtype assignments.

The classification of F-type pyocins has primarily been based on variation within their predicted specificity-determining regions. Saha et al. (2023) described 12 F-type tailocin subtypes (F1–F12), characterized by a conserved structural gene cluster and substantial sequence variation in the distal region containing the predicted central fiber and specificity-associated proteins.

During the preparation of this manuscript, Ibarguren-Quiles et al. (2026) published an additional classification of F-type tailocins, proposing designations F13–F24. Because these designations overlap with those initially assigned to the previously undescribed clusters identified in our study, we examined the reported sequences and genomic architectures to determine whether the two classification schemes could be reconciled.

In our comparative analysis of the F-type sequences published by Ibarguren-Quiles et al. (2026), we compared them with previously characterized reference subtypes using protein sequence alignments and phylogenetic reconstruction of the predicted specificity-determining regions. Several of the newly designated subtypes grouped closely with previously defined F-types, including F16/F17 with F7, F22 with F12, and F21 with F11. We also observed differences in the reported orientation of predicted coding sequences within several specificity-associated regionsand the presence of intergenic regions that differ from established F-type architectures. While such differences cannot be excluded as genuine biological features, they also raise questions concerning gene identification and the completeness of the reported specificity regions. Importantly, the presence of an altered gene arrangement or the absence of a recognizable protein homologue does not, by itself, establish that a predicted tailocin cluster is nonfunctional.

Given these uncertainties, we did not use the F13–F24 assignments proposed by Ibarguren-Quiles et al. as reference subtypes for classification of the tailocins in our collection. Instead, we retained the previously characterized F-type reference framework described by Saha et al. (2023) and classified our clusters using comparative gene organization, protein sequence similarity and phylogenetic relationships within the predicted specificity-determining regions.

Three distinct F-type architectures identified in our collection could not be assigned confidently to the previously characterized reference subtypes. These were provisionally designated F13, F14 and F15 during our analysis. These designations are study-specific and should not be interpreted as equivalent to the identically numbered subtypes reported by Ibarguren-Quiles et al. (2026).

References

Saha S, Ojobor CD, Li ASC, et al. 2023. F-Type Pyocins Are Diverse Noncontractile Phage Tail-Like Weapons for Killing *Pseudomonas aeruginosa*. *Journal of Bacteriology* 205:e00029-23.

Ibarguren-Quiles C, Blasco L, López-Causape C, et al. 2026. Identification and functional insights into new phage tail-like bacteriocins targeting *Pseudomonas aeruginosa* as new antimicrobials. *Microbiology Spectrum* 14:e02894-25.

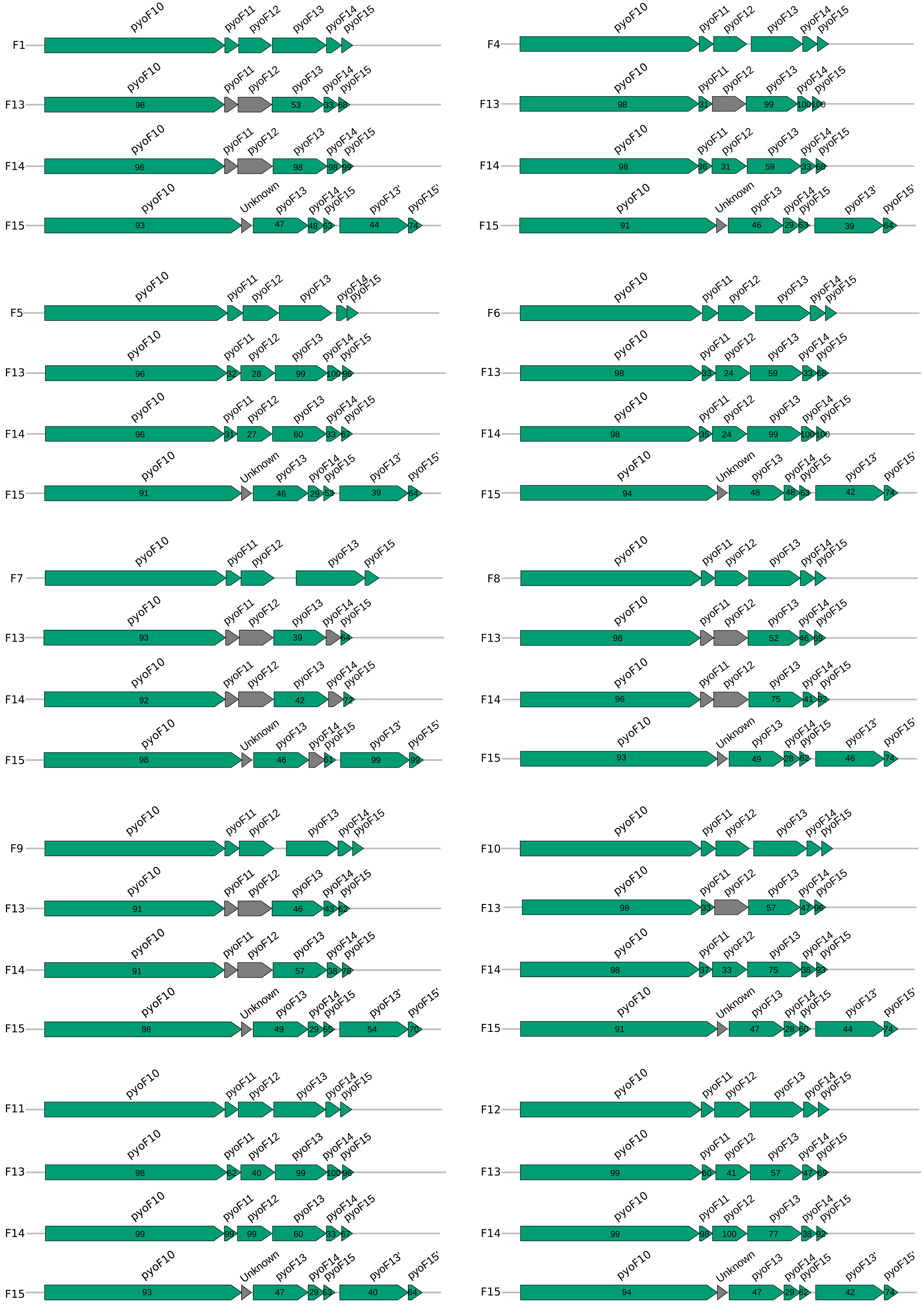
Fig S1. Comparison of the F-type tailocin specificity regions of three previously undescribed tailocin, F13, F14 and F15 with each reference tailocins.

The number within each arrow indicates percentage similarity to the corresponding reference. Green indicates regions with similarity, and grey indicates no detectable similarity.

###### Text S2. Amino acid sequences of the specificity-determining regions of tailocins F13, F14 and F15.

F13

>pyoF10

MNKTITGHKGGSKKPRQPVEMPDSVRSIARAKILLALGEGEFDGGVDGRSIYLDDTPLLAADGSVNFPGVTWEFRPGSVDQEHIAGVPAVENELAVGVELKSDAPWVRAVSNTQLSAVRLRLSWPAIQRQQENGDVVGYHIDYAIDIAVDGGAWQEALKASLDDKSTSRYERSHRVDLPEARSGWQVRVRRLTPNQNNNRIADTMRVEAITEVIDAKLRYPNTALLFVEFDASQFQSIPQISVEARGRRVRVPSNYDPQTRSYSGTWDGSFKSAWTSNPAWHWYDIVLHKRFGLGRRIDASMVDKWSLYRIAQYCDQSVPDGKGGQEPRFSCNLYLQSRAEAWTVLRDLAAIFRGMSYWSGAEMVAVSDMPEDEAYTFSPSNTVRGDDGSHFNYSSSRQRDRHTLALVNYDNPGNGYQSQPVAVNNDRAQRRYGISQLEITAIGCTSEGEAQRRGQWALLTEELEQDAVTFRTGMDGRGLAPGKIIAVADPVKSGKQIGGRLSAVDGRALTLDRDVEARPGDRLLVNLPNGKAEARSVQSVVGRVLSVTAAYSETPRPQGQWALQSNSLTTQRFRIMSITRPQDNLFEITALQHNASKFDAIDNGARIELPPVTSIPPGVQAPPQNVRIKAFTKVDQGLAVTSLSASWDAAPNAVAYEAEWRKDSGNWVRVPRTSALGFDVPGIYAGRYLVRVRALNVMEVGSVYASSEETALEGKTTPPPALAYLRCVAGPWRIGLEWGFPASGAADTAYTEIQQSATPGGSEETARALGLFAYPGNTHLVSPIPAGERLAFRGRLIDRSGNVGAWSNWVTGTSSSDASEYNQLITQEYVESALGQQFFSDIERMQVDIGGLQKQVGDLADILLYDPAKVYAKNDMVRQGQRLYQALKAVPAKTAPPNAAYWSDIGQSLETANGLAQQVASHTAEISELDGRIEAAASNLDVLQAAARGEPATGEKADALKGWDTIARAATEVTVRANEDEAQAKRTSLLEARTGTAEGRIATVESVVASNNAVTVQRLDQLSGQVASNASAISTEQTVRANADSALGQRVDTVSARTDTNEANIQTTSQAVTSLDGNVKALYSVKLQAHANGQKYAAGWQLGFDSGTSVTTMAFQADRFLWFNSSSGQTVAPVSIVGGQMFINNAMIQDGSITNAKIGNVIQSRNYISGQSGWQINKSGELEINASSVSATSRFVGGKWTITDNETGIVVVEISV

>pyoF11

MAKLIIRDRVTGRVKVDISSRITKRLGFFSIGASAGSIVVSGFSDGTPWWAWLVEYDFINFPFPTITIVGNTLSWTKPSVNIPLTIQYGIY

>pyoF12

MGRVIVRNPGGVVVIDDTYVNSAVAARGTVTPSASTTFIYPAATISYIPRRSDSLPKIAVSMTGAFYVAKTEVASGRVSWTVVSVSGTPISYFIFDDPLDGAATGSLVLRNKTTGRVTFDSDLDYLRVVGTYTMQRSENNKRFPLLPGREYALISLVTTYHSYQSQVNPPNGGLWVWGMSSSTAEIRSNTLYIELVAIAGGTRTGPTNTFSYRGGDAVVMVIDVTGF

>pyoF13

MAWYSAGTVAVTANSPTVTGTGTQFSSNARVGDAFRGPDGRWYEVTNVASSTVISITPNYQGSTASGQPYAVAPILGYDKDLSDRFNQIAMDWGATLAGIKPWAIASTGSQAQADMGITEVGRAINGASTVGNALGFLGGVSKTQAPMALDMDTVNESGWFSITPNTYNVPLGNNNISGVNGHVALSMVFDASTRYQLFFVRNTNLPEVWYRSCTNGTWKEWVRFYTTDNIVGSVTRRLVTGKPTGAVMESGTTSNGWYVRFADGTQMAAARSEPGLSFGANVIQLPAAFVTGFNTGVTCNWIPSSGWPATAGQGVRGAYLNGSSSVSFATAQALGANDTITVMAVGRWY

>pyoF14

MRIELSPVVVLPEDSTDMDVMVSGDSIAVSGVMYDFSQLPEGGYLPASAIHEGPFSGRVTRAGGEICLTLVFPIRGSYSEAAKFPVPIHIVEDGTVELPK

>pyoF15

MIDWNMMKTPDQVSRERVQQEYDAVVARRAEAYRLESDPIKTEVEFDSIRAGVETDYSAWLAKVEEIKARYPLPRI

F14

>pyoF10

MNKTITGHKGGSKKPRQPVEMPDSVRSIARAKILLALGEGEFDGGVDGRSIYLDDTPLLAADGSVNFPGVTWEFRPGSVDQEHIAGVPAVENELAVGVELKSDAPWVRAVSNTQLSAVRLRLSWPAIQRQQENGDVVGYRIDYAIDIAVDGGAWQEALKASLDDKSTSRYERSHRVDLPEARSGWQVRVRRLTPNQNNNRVADTMRVEAITEVIDAKLRYPNTALLFVEFDASQFQSIPQISVEARGRRVRVPSNYDPQTRSYSGTWDGSFKSAWTSNPAWHWYDIVLHKRFGLGRRIDASMVDKWSLYRIAQYCDQSVPDGKGGQEPRFSCNLYLQSRAEAWTVLRDLAAIFRGMSYWSGAEMVAVSDMPEDEAYTFSPSNTVRGDDGSHFNYSSSRQRDRHTLALVNYDNPGNGYQSQPVAVNNDRAQRRYGISQLEITAIGCTSEGEAQRRGQWALLTEELEQDAVTFRTGMDGRGLAPGKIIAVADPVKSGKQIGGRLSAVDGRALTLDRDVEARPGDRLLVNLPNGKAEARSVQSVVGRVLSVTAAYSETPRPQGQWALQSNSLTTQRFRIMSITRPEDNLFEITALQHNASKFDAIDNGARIELPPVTSIPPGVQAPPQNVRIKAFTKVDQGLAVTSLSASWDAAPNAVAYEAEWRKDSGNWVRVPRTSALGFDVPGIYAGRYLVRVRALNVMEVGSVYASSVETALEGKTTPPPALAYLRCVAGPWRIGLEWGFPASGAADTAYTEIQQSATPGGSEETARALGLFAYPGNTHLVSPIPAGERLAFRGRLIDRSGNVGAWSNWVTGTSSSDASEYNQLITQEYVESALGQQFFSDIERMQVDIGGLQKQVGDLADVLLYDPAKVYAKNDMVRQGQRLYQALKAVPAKTAPPNAAYWSDIGQSLETANGLAQQVASHTAEISELDGRIEAAASNLDVLQAAARGEPATGEKADALKGWDTIARAATEVTVRANEDEAQAKRTSLLEAWTGTAEGRIATVESVVASNNAVTVQRLDQLTGQVASNASAISTEQTVRANADSALGQRVDTVSARTDTNEANIQTTSQAVTSLDGNVKALYSVKLQAHANGQKYAAGWQLGFDSGTSVTTMAFQADRFLWFNSSSGQNVAPVSIVGGQMFINNAMIQDGSITNAKIGNVIQSNNYVSGQTGWQINKTGGIELNASSVNATSRFTGGKWTITDNATNIVVVEISV

>pyoF11

MATFIIRDRLTGRVKVDLSSRITKQLGIISTGNSAGSIVVPEFSGGSPWWSWIPDIEFVNFNLPSITVSGNTLSWSTPPRSISIVYGIY

>pyoF12

MARVIVRNPSGAVVIDDSFVNTALKAKGAVTTANDGNGVISAVVSHTAISSSRLPILALSSNQLVYLSKVQRNGTSVSWKVATQSEGSVSYYIFDDPSSTSAAGSLVLRNAATDVVTFDSDLDYLKVVGVYVTPKGTGVATYQLPPGRVYAIVPLASSYSTQVGPAPSPPNPPPPFPPKWRIELMDASASRISGNTLTVERVTVYNRLLQGGVTNQTYYSGGDSAVMIVDVTSL

>pyoF13

MVWYSTGTVAVTANSPTVTGTGTQFSSNARVGDAFRGPDGCWYEVTNVASSTVISIKPNYQGSTASGQPYAVAPILGYDKDLSDRFNQIAMDWGATLAGIKPWALSNTGTQAQADMGMTAVGRGLNAAATAENALSFIGGMPKSMSNLRAVSDANNVPNECGFYGIGASPWANLPPGVDGINPIGSMLYHHPYDVSTAVQMLIPRTSDLMYFRRKLSGNWGAWVRLLSDKQLVGTVSVDGSNVPNGAVMQQNGTTAINVGTSLRFADGTQIIYAKLRLEFSAVDILTRQYTFPMSFFEPPNVTATLIQGQQSDINPLQFQQLGPVLVAATTVSACNVRVMRPTYVSSGWASGNFIDCSVNAVGRWR

>pyoF14

MKFLLKPDLQVGLPGQERVSSVSVNGLRLTIDGVEFDFSPLAVGGYLPPEAYINITPLQEVEVRSNFLLVRYIHQVTADILTAYRAEIEPILVEVDGPVELPK

>pyoF15

MNIDWSQLRTPEQQAAERLQAEYDAAAAARANAYRLESDPLKTEAEFDAIKAGTEPDYSDWIAKVEEIKGRYPLP

F15

>pyoF10

MNKTITGHKGGSKKPRQPVEMPDSVRSIARAKILLALGEGEFDGGVDGRSIYLDDTPLLAADGSVNFPGVTWEFRPGSVDQEHIAGVPAVENELAVGVELKSDAPWVRAVNNTQLSAVRLRLSWPAIQRQQENGDVVGYRIDYAIDIAVDGGAWQEALKASLDDKSTSRYERSHRVDLPEARSGWQVRVRRLTPNQNNNRIADTMRVEAITEVIDAKLRYPNTALLFVEFDASQFQSIPQISVEARGRRVRVPSNYDPQTRSYSGTWDGSFKSAWTSNPAWHWYDIVLHKRFGLGRRIDASMVDKWSLYRIAQYCDQSVPDGKGGQEPRFSCNLYLQSRAEAWTVLRDLAAIFRGMSYWSGAEMVAVSDMPEDEAYTFSPSNTVRGDDGSHFNYSSSRQRDRHTLALVNYDNPGNGYQSQPVAVNNDRAQRRYGISQLEITAIGCTSEGEAQRRGQWALLTEELEQDAVTFRTGMDGRGLAPGKIIAVADPVKSGKQIGGRLSAVDGRALTLDRDVEARPGDRLLVNLPNGKAEARSVQSVVGRVLSVTASYSETPRPQGQWALQSNSLTTQRFRIMSITRPEDNLFEITALQHNASKFDAIDNGARIELPPVTSIPPGVQAPPQNVRIKAFTKVDQGLAVTSLSASWDAAPNAVAYEAEWRKDSGNWVRVPRTSALGFDVPGIYAGRYLVRVRALNVMEVGSVYASSEETALEGKTTPPPALAYLRCVAGPWRIGLEWGFPASGAADTAYTEIQQSATPGGSEETARALGLFAYPGNTHLVSPIPAGERLAFRGRLIDRSGNVGAWSNWVTGTSSSDASEYNQLITQEYVESALGQQFFSDIERMQVDIGGLQKQVGDLADILLYDPAKVYAKNDMVRQGQRLYQALKAVPAKTAPPNAAYWSDIGQSLETANGLAQQVASHTAEISELDGSLTAQASRLGVLQAATRDDADDGNGAMADALRGWKTVARAAQEETVRATENEAQATRTTLLEARTADAEGRIATVERVATSDRQATAQRLDQLSASIGGTAASLQSEQTARANADSALAQRIDTVQARTDTNSAAIQTTSQAVTSLDGNVKAMYSVKLQAHANGQKYAAGWQLGFDSGTSVSTMAFQADRFIFFDSLSGATVAPVLITGGQIYINSALIRKASITSAHIEDATIESTKIKDASITGVKIADGEITGAKIGVAQIDTLLLKGNAVTLPNYSETSSRRSLGTVAVDVLSTHVIEYKYPASVSVVVNLSAKGVVAGDYIPVVYVELWLKKVGAEPHKIASRTILQTFSTQENSGSIVVGTAVDAGSYTFILKAYRYVYAADMTFASIQTTGILR

>pyoF11

MRKFVEYDGFGEIVAVHLVSGDGEFVSSLGYEFLEVDVLLDISDCLVRGGSIVAREKCIDRVGIGFS

>pyoF13

MVLYFGGCVSWYSLGTVSVAFNSEVVSGKSTDFVSNVRTGDAFRGPDGRWYEITNVTSATVISIKPNYQGATASGQVYAVVPIHGYSKNLADQFRDINNQWGATLAGIKPWAVSSTGQQAQADMGISAVGRALNNASTPANALSYLGGVAPNQMGWAGNAMNTADLDSLTVSGLYAHGTAVPSPVNNAQGYVLHMQHGNPDFAVQQWYQLNSATGQYMRIKAGGNWSRWVLQYSQFNLVGLASFDASNNPSGAIIQRGGTVGFNEYVRYADGTQICWGNTTTNVGATMAYQPAGTLSFYITPVAYSWGFPVSFSRPPSVMVNPMRAAGNNASRPWGSTMSVTETLFSWYGYDTASVASGMAASYVAMGRWN

>pyoF14

MKLLLKPLLQQGITPDRERLSDVQVRGSVFILDGVEYDFGRMQPGGYLPPEAYHGTPFIDIRFVDGDRLYLHYIHQVTSEVMMQFPREVESIPVDQDGKVEVAFSYEHPMG

>pyoF15

MNIQWDKYVSPAKAAAEVRDQALVSAQAKRLLAYREESDPLKTEAEFDAIKVGVEPDYGAWIAKVEEIKSRYPMPE

>pyoF13'

MPWYSTGTVSVVLNSDTVTGSGTAFSANARAGDAFRGPDGRWYEIGNVSSAIVLTIKPAYQGATANGQAYSITPVQGYSKALADQLRDLNNLWGSTLAAVKPWATAATGPAALDDMGFGVTGKALAVSATPVAARSALGVPAVGDYGIGLTAGSSNTLSDANVVIPNGIYRVASTTAGTMLGSYIGQMLHAEQQGGYGVQLVMAAQTPPQMRMRVKNAGAWQAPVDILTSNDAANMPLVNLMPDSGRYAGTVNPLAITLAQPWANSTFSSGWNGASFMDGGKFTHDNSSNGGGGAELNARIQSLLQTMGRSAGGARYGVEFHVAVMTAGIGRANESVGLDGGSRFLAMTNNSRALFCSNQWATVVMWVRVESGSMHIATPAQTTVAVWINGAAKSPGHVLTPAEGWVHVRVATRAWGGYDNAFPYFHTVPGSAVAMACPAWFGGLADVGIHTAPIATINGASAA

>pyoF15'

MMKRILLDGELFAENSLSTLAEVAILADIDVSRLSFHPDDLFAEANKKRQDAYRLESDPLRLEAEYDALKAGIEPDYRAWVAKIDEIKARYPLP
